# Atrial Ectopic Beat Types and Atrial Fibrillation Risk

**DOI:** 10.64898/2026.12.01.26369447

**Authors:** Nick L. van Vreeswijk, William F. McIntyre, Albin Edegran, Alexander P. Benz, Yuri Blaauw, Gunnar Engström, Elżbieta Gajewska-Dendek, Taya V. Glotzer, Jean-Baptiste Guichard, Philipp Krisai, Maciej Kulesza, Pyotr G Platonov, Rajiv S. Rama, Stavros Stavrakis, Emma Svennberg, Michiel Rienstra, Jeff S. Healey, Linda S. Johnson

## Abstract

**Background:** Atrial fibrillation (AF) can be triggered by atrial ectopic beats, but ectopics are too common to be good risk markers on their own.

**Methods:** We used artificial intelligence (AI) to identify atrial ectopic types associated with AF on ambulatory ECG. We included 6,103 patients (age 69±13, 44% male) with ≥14 days of monitoring, ≥100 atrial ectopics and no AF≥30s in the first 48h. Beats were detected and classified using an FDA-approved AI algorithm (DeepRhythmAI, MEDICALgorithmics). We extracted ≤100 random atrial ectopic beats per patient (561,602 beats), and trained a convolutional neural network to measure 23 morphologic and interval-based characteristics. We derived atrial ectopic beat types with a Gaussian mixture model, and tested whether the type mix in the first 48h predicted AF≥30s during the remainder of monitoring (≤30 days) using Cox models adjusted for age, sex, atrial ectopic frequency, and mean sinus heart rate.

**Results:** We identified six different atrial ectopic beat types; two predominated: “typical post-sinus ectopics” (47.5%) and “early post-sinus ectopics” (40.1%). AF occurred in 934 (15.3%) of patients. Early post-sinus ectopics, with short coupling intervals and long pauses, were associated with AF (HR 1.06, 95%CI 1.03-1.09/10% increase in proportion). Each additional type also predicted AF (HR 1.20 95%CI 1.13-1.28/additional type). There were substantial differences in AF occurrence in patients with different atrial ectopic types; in patients with 50-249 atrial ectopics/24h, AF occurred in 16.1% (95%CI 10.9– 21.4%) when >75% were early post sinus ectopics versus 5.3% (95%CI 3.3–7.4%) when >75% were typical. Very high AF rates, 29.1% (95%CI 22.8-35.4%), were seen with >75% early post-sinus, ≥1000 atrial ectopics/24h, and ≥3 types.

**Conclusions:** A novel AI pipeline identified an atrial ectopic type (≈40% of ectopics) associated with AF occurrence, and showed that having several types is also associated with AF risk.

**Clinical Perspective:** *What Is New:*

- Electrocardiographic characterization of more than half a million atrial ectopic beats identified six distinct beat types with different morphological and temporal characteristics.
- Atrial ectopic beats characterized by short coupling intervals and long post-ectopic pauses were associated with subsequent atrial fibrillation independently of overall atrial ectopic beat frequency.
- Greater diversity of atrial ectopic beat types was independently associated with atrial fibrillation occurrence.

*What Are the Clinical Implications?:*

- Characterization of atrial ectopy beyond conventional beat counts may refine atrial fibrillation risk stratification.
- Patients with similar atrial ectopic beat frequencies may have substantially different probabilities of atrial fibrillation detection depending on the predominant ectopic beat type.
- Following prospective validation, automated characterization of atrial ectopy may help individualize the duration of ambulatory ECG monitoring.

## Introduction

When clinical atrial fibrillation (AF) is detected, treatment can reduce the risk of stroke, heart failure, and death.^1,2^ Since AF is common, and often occurs infrequently and without symptoms, long-term monitoring with electrocardiograms (ECGs) is performed in vast amounts of patients to rule in or out AF every year.^3,4^ For this reason, prediction of AF from shorter recordings is a desirable prospect; this would enable risk stratification with appropriate healthcare utilization with shorter monitoring in low-risk patients and longer monitoring in high-risk patients.

Atrial ectopic beats arise outside of the sinus node, disrupt sinus rhythm, and are associated with risk of AF, ischemic stroke, and mortality. ^5–8^ It is well-known that ectopics from the pulmonary veins trigger AF episodes. Short-coupled atrial ectopic beats, that occur quickly after the preceding beat, have been linked both to pulmonary-vein origin and to greater atrial mechanical dysfunction, fibrosis, and AF susceptibility. ^9,10^ Several factors limit the usefulness of atrial ectopic beat frequencies to predict AF: atrial ectopic beats are present in a large proportion of the population, ^11^ and their day-to-day variability is high.^12^ In patients with very few or no atrial ectopic beats the risk of AF is low, but the association between number of atrial ectopics increases once daily ectopic counts reach 50, and plateaus already at 250 atrial ectopic beats daily. The median daily atrial ectopic beat frequency is in this range, implying that if an atrial ectopic beat frequency were used as a risk marker for AF, about half of monitored patients would be considered at elevated AF risk.^12,13^

Atrial ectopics arise from diverse mechanisms and locations, in the atria or the pulmonary veins, all with unique ECG signatures. We hypothesized that differences in electrographic presentations could be used to identify patients with differing risks of AF episodes. The workload to measure, group, and analyze these ECG features exceeds human capabilities. In the AI Phenotyping Atrial ectopy on Long-term Outpatient Monitoring for Atrial fibrillation (AI PALOMA) study we thus aimed to develop and test an AI pipeline to identify atrial ectopic beat types with differential associations with AF occurrence on ambulatory ECG monitoring.

## Methods

### Data availability

The data that supports the findings of this study are derived from patient ECGs and are not publicly available due to privacy concerns but will be made available after a request for access to the corresponding author for the purpose of reviewing the study results and at the cost of a data preparation fee. No requests that include a commercial interest will be approved. Data are located in controlled access data storage at Medicalgorithmics. A response to a request to access the data can be expected within 2 months.

### Study population and ECG monitoring

The study population was drawn from a dataset consisting of 13,610 patients who had been referred to and completed an ambulatory ECG recording for ≥14 days using the PocketECG device (MEDICALgorithmics, Warsaw, Poland), in the USA in the year 2021, for a clinical indication. PocketECG is a full disclosure ambulatory ECG device that records and transmits ECG signals with a sampling rate of 300 Hz, using limb lead configuration (lead II and III). The PocketECG recordings included in this study were analyzed using DeepRhythmAI (MEDICALgorithmics, Warsaw, Poland), a state-of the art artificial intelligence (AI) model that identifies QRS complexes and classifies beats, and has been shown to have superior sensitivity for the detection of arrhythmias compared to ECG technicians.^14^ The derivation of the study population, and the processing of the ECG signal to derive atrial ectopic beat types is described in Figure 1 A-B. The entire signal was annotated beat-to-beat with DeepRhythmAI for all patients, and patients with AF episodes ≥30s within the first 48h of recording were excluded (n=950). The study sample included 6,118 patients who had ≥100 atrial ectopics in the first 48h of recording (≥50 per day), from which we extracted ≤100 randomly chosen atrial ectopics per patient based on DeepRhythmAI annotations. Fifteen patients had no analyzable atrial ectopic beats due to noisy signals; the final sample included 6,103 patients with atrial ectopic characterization. (Figure 1A). Each atrial ectopic beat was extracted with 20 seconds of surrounding ECG signal in which it occurred. The Swedish Ethical Review Authority waived the requirement for ethical approval (decision 2019-03227) and did not consider individual informed consent necessary.

**Figure 1.**
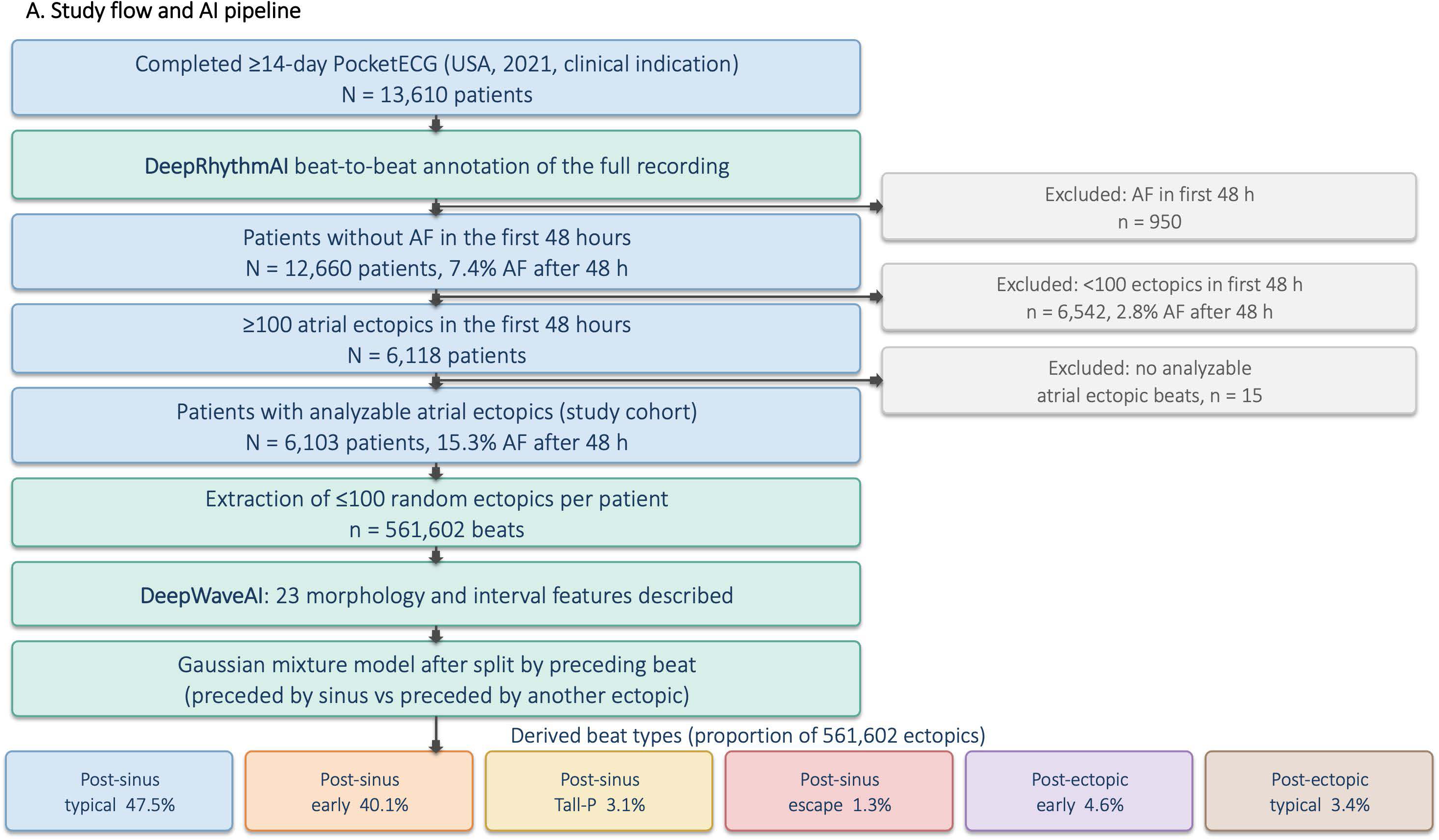
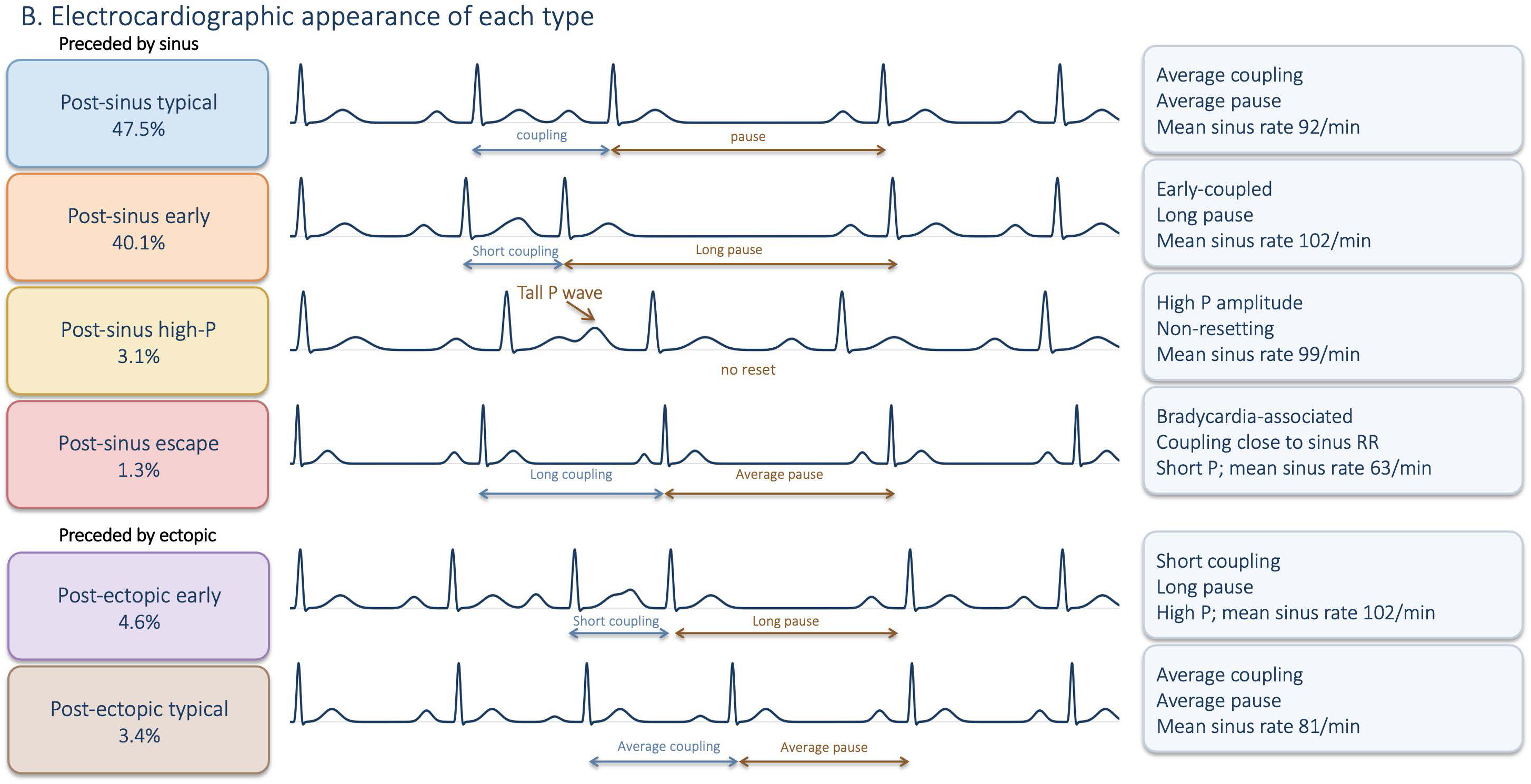
Schematic overview of the study population and AI pipeline (A) and of the derived atrial ectopic types (B)

### Extraction of atrial ectopic beat features

To measure potentially relevant electrocardiographic features that describe atrial ectopics we custom built and trained a convolutional neural network (CNN) model to identify and measure the ECG waveforms (P, Q, R, S and T waves, DeepWaveAI, MEDICALgorithmics, Warsaw, Poland) in the extracted beats. DeepWaveAI was trained on 109,241 ECG strips obtained from 74,568 patients; more detail can be found in Supplemental Appendix 1.^14^

We used DeepWaveAI to extract detailed electrocardiographic features from the detected atrial ectopic- and surrounding beats, that describe the morphology of the ECG waveforms, the ECG intervals and ratios describing their relation to surrounding beats and heart rates. For morphological measurements, such as P-wave amplitude and duration, both leads were measured and the maximal value used. In total, we extracted 23 different features (Table S1, Figure S1). Extracted atrial ectopic strips with a signal too noisy to analyze were excluded, resulting in a total of 561,602 successfully characterized atrial ectopic beats.

### Identification of atrial ectopic beat types

A Gaussian mixture model was used to perform an unsupervised clustering of all atrial ectopics into six distinct types, based only on the electrocardiographic features extracted by DeepWaveAI. This model groups the beats into types, by assuming that the data arise from several different overlapping normal distributions.^15^ Before the individual ectopic beats were fed to the Gaussian mixture model, we separated them according to whether they were preceded by a sinus beat or another atrial ectopic beat. The Gaussian mixture model then derived atrial ectopic subtypes by considering their individual waveform morphology and interval characteristics. This resulted in four types of atrial ectopics preceded by a sinus beat, and two types that occurred subsequent to another atrial ectopic, as part of an atrial run or couplet. An overview of the ectopic beat types with a schematic representation of their characteristics can be found in Figure 1B. A small proportion (n=139, 0.02%) of extracted atrial ectopic beats were preceded by pauses or junctional beats; these were omitted from the clustering approach.

### Statistical methods

Each patient was described according to the overall frequency of atrial ectopic beats in the first 48h, the number of atrial ectopic beats of each type, and the number of different atrial ectopic types present. The total atrial ectopic beat count and the individual’s proportion of each atrial ectopic type was used to determine the total number of atrial ectopic beats of each type for each individual patient. We used the first 48h of the recording to assess the occurrence and frequency of each ectopic beat type. AF occurrence during the remainder of the monitoring session (up to 30 days) was used as the outcome. We tested the association between atrial ectopic types and AF in Cox regression models with recording duration as time-scale, and with adjustment for age, sex, overall atrial ectopic beat frequency in the first 48h, mean sinus heart rate in the first 48h, and the proportion of atrial ectopics of each type (per 10% increase in proportion of the patient’s total atrial ectopic beat count). We describe the association between beat types and AF risk in terms of the proportion of each type that each patient has instead of using frequency strata to avoid confounding by a patient’s total ectopic beat frequency. Finally, since the presence of several different atrial ectopic beat types could be considered a marker for more widespread atrial disease,^11,16^ we also tested whether a higher number of atrial ectopic types present in the same patient was associated with increased AF risk by adding this variable to the model.

The occurrence of AF on the remainder of the monitoring session is reported across strata of age (<65 years or ≥65 years), atrial ectopic frequencies and type proportions that were specified after consideration of the identified types, their frequency and their associations with AF. Confidence intervals for AF proportions were derived with bootstrapping. The degree to which the atrial ectopic type information improved prediction of AF was tested using Harrell’s C-statistic.

## Results

Among the 6,103 patients with atrial ectopic type data the mean age was 69±13 years, and 44% were male. During a mean recording time of 23 days after the initial 48h of recording, 934 patients (15.3%) had episodes of AF on the remainder of the ECG recording (471 males and 463 females).

We identified two predominant atrial ectopic types that occurred after a sinus beat and together accounted for 87.6% of all atrial ectopic beats. In comparison to the other types, one of these, the “*post-sinus typical”* atrial ectopic, had an average coupling interval to the preceding beat, and an average compensatory pause and constituted 47.5% of all atrial ectopics. The other dominant type, the “*post sinus early ectopic*” had shorter coupling intervals, longer compensatory pauses and composed 40.1% of all ectopics. There were also four infrequent types. The “*post-sinus tall P*” type (3.1%) with tall maximal P amplitudes, long P-wave durations and without pronounced sinus reset, the “post-sinus escape” type (1.3%) occurring during low heart rates with long coupling intervals and minimal disturbance of the underlying sinus rhythm, the “*post-ectopic early*” type (4.6%) with short coupling after an ectopic beat, and the “*typical post-ectopic*” beat (3.4%), Figure 1 A-B, Figure 2A. The distribution of the types differed somewhat across age and sex groups (Figure 2B); the post-sinus typical type was more common in patients ≥65 years.

**Figure 2.**
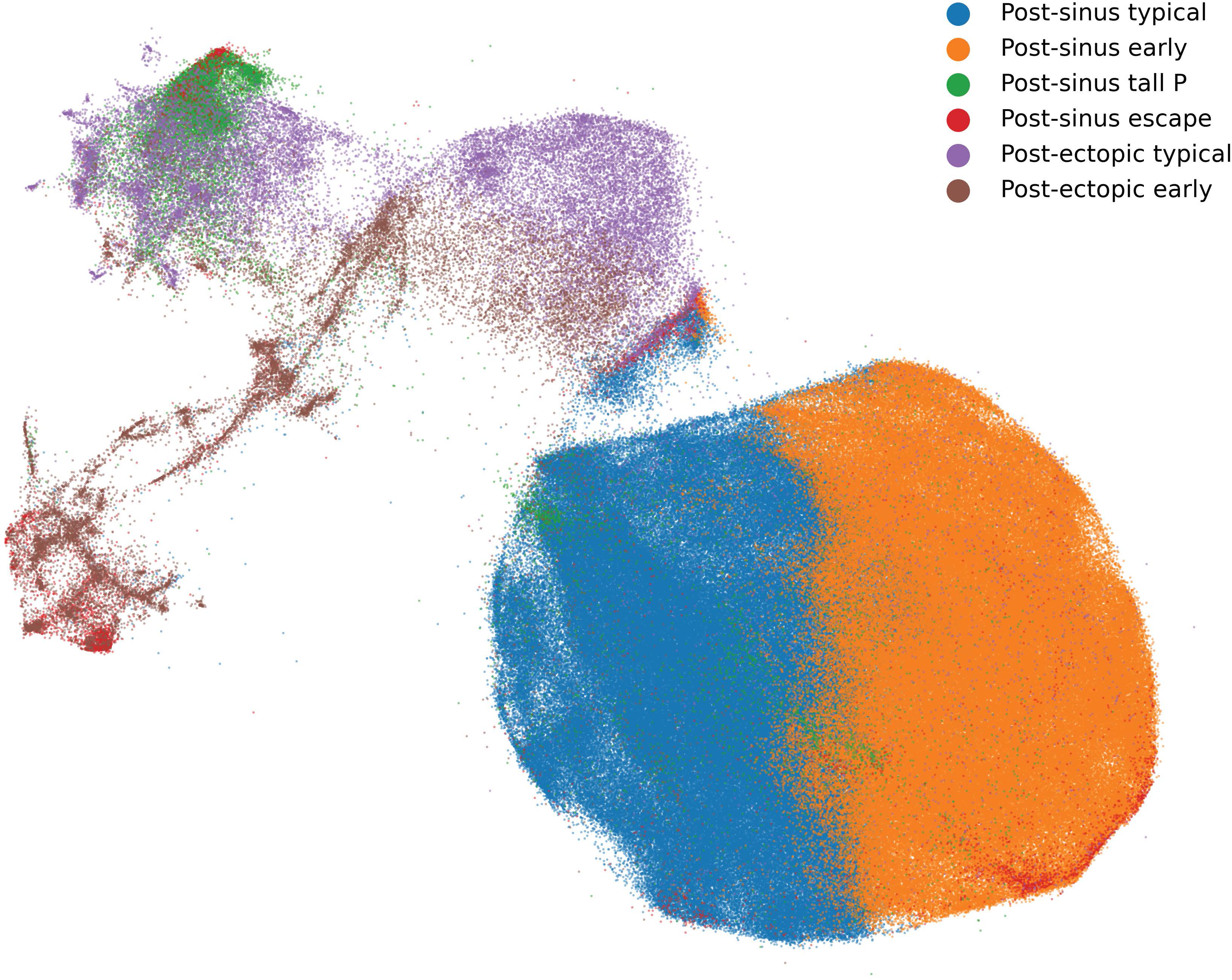
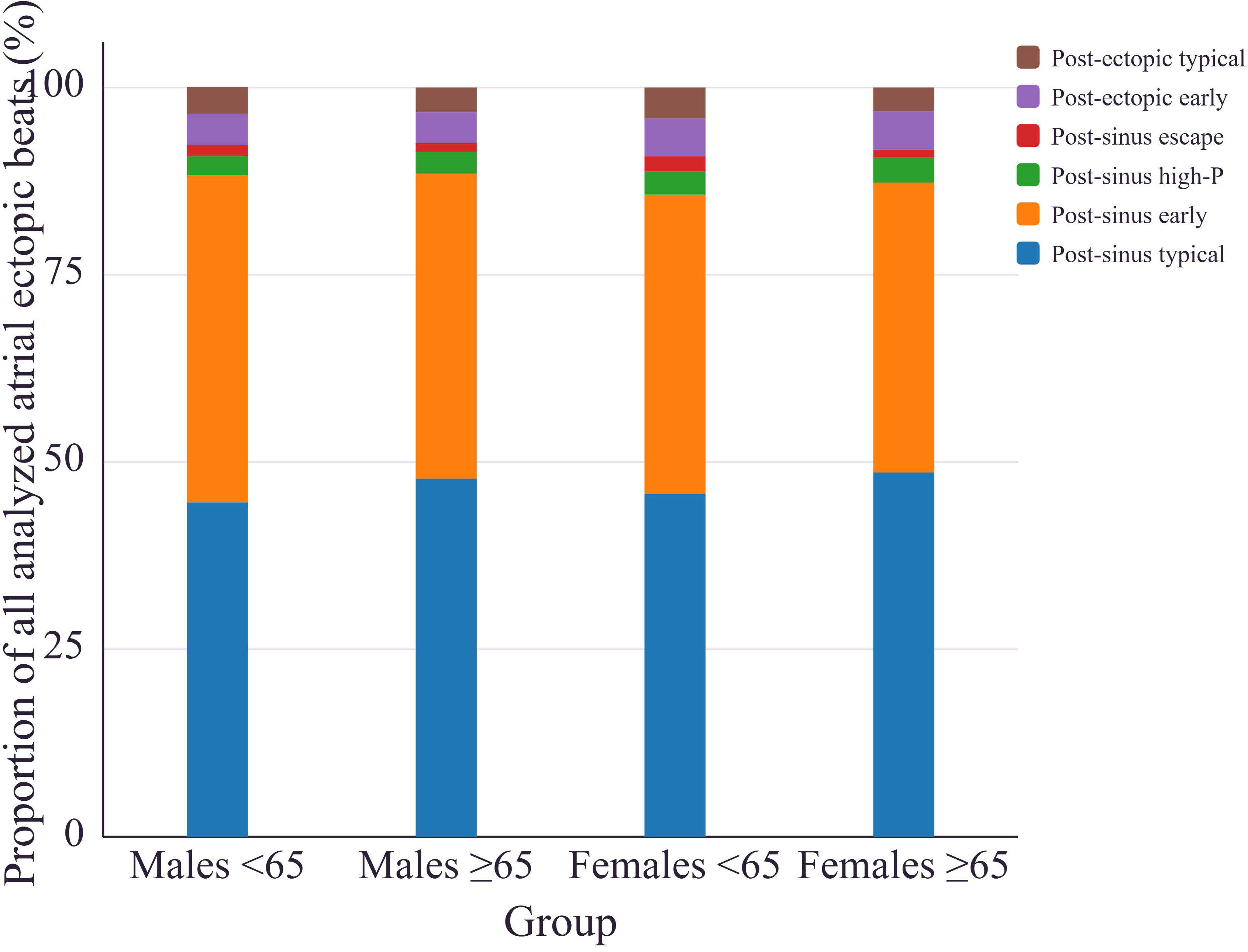
(A) Atrial ectopic beat types derived using Gaussian Mixture Modeling on electrocardiographic characteristics. Two-dimensional visualization of Gaussian mixture model, showing four atrial ectopic beat types preceded by a sinus beat and two atrial ectopic beat types preceded by an ectopic beat. (B) Distribution of atrial ectopic beat types according to age and sex. Each bar represents the total distribution of atrial ectopic beat types within the respective subgroup.

The two dominant atrial ectopic beat types differed with regards to AF occurrence; after multivariable adjustment, an increasing proportion of post-sinus early atrial ectopic beats was associated with AF occurrence (HR 1.06, 95% CI 1.03–1.09 per 10-percentage-point increase; Figure 3). Higher post-sinus typical proportion, generally seen in patients with fewer post-sinus early beats (Spearmans rank r= -0.68, p < 0.001), was associated with lower AF occurrence. Since statistical power to detect independent associations for the infrequent types was limited, they were entered in analyses as either present or absent, and according to how many types were present in a patient. Kaplan-Meier curves for the association between the rare ectopic types and AF occurrence are shown in Figure 4 a-d; patients with short-coupled ectopics of the post-ectopic early type and patients with post-sinus escape type had increased AF occurrence. Increasing numbers of atrial ectopic types were also associated with higher risk of AF, HR 1.16 [95%CI 1.09-1.23] per additional type (Figure 5A). As a post-hoc analysis, we tested a fully adjusted model including the number of atrial ectopic beat types and the post-sinus early ectopic proportion. Both the post-sinus early proportion (HR 1.08, 95% CI 1.05–1.11 per 10-percentage-point increase) and the number of atrial ectopic beat types (HR 1.20, 95% CI 1.13–1.28 per additional type) were independently associated with AF. A forest plot for a model with post-sinus early beat proportion and number of rare types is shown in Figure 5B. In this model, besides post-sinus early type proportion and number of atrial ectopic types, male sex, total atrial ectopic beat frequency and mean heart rate predict AF occurrence, but age does not.

**Figure 3.**
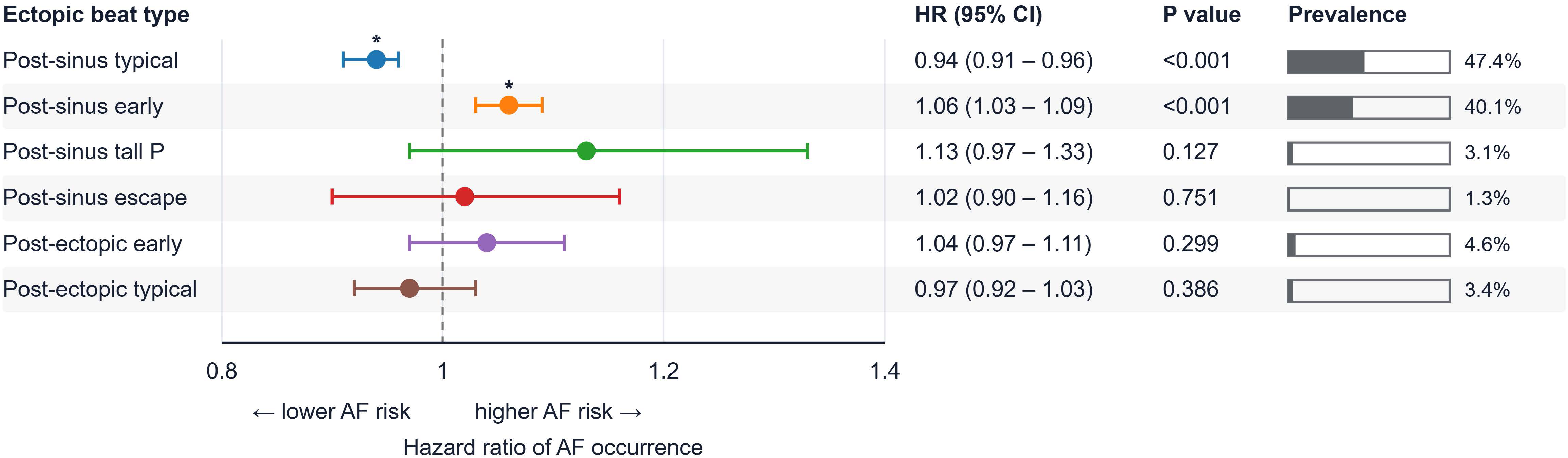
Association between atrial ectopic beat type proportions and AF occurrence. Hazard Ratios (HRs) are shown per 10% increase in atrial ectopic type proportion. Cox regression models were adjusted for age, sex, mean sinus heart rate, and log10-transformed total atrial ectopic burden during the first 48 hours. Error bars indicate 95% confidence intervals and * denotes statistical significance. Bars on the right show the overall prevalence of each subtype.

**Figure 4.**
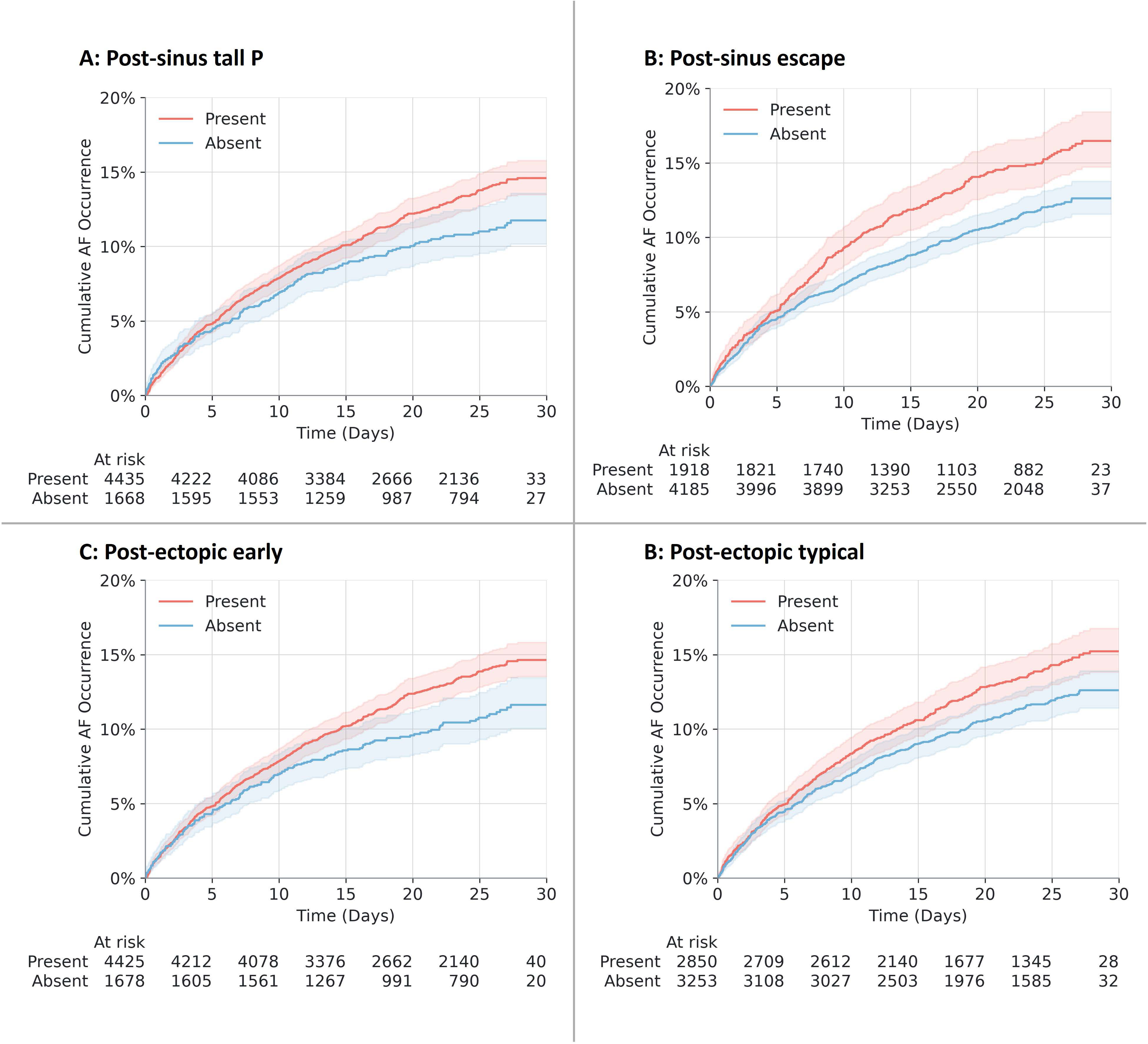
Kaplan–Meier curves for atrial fibrillation occurrence according to the presence of rare atrial ectopic beat types, Post-sinus tall P (A), Post-sinus escape (B), Post-ectopic early (C), and Post-ectopic typical (D) Shaded areas indicate 95% confidence intervals; numbers at risk are shown below each panel.

**Figure 5.**
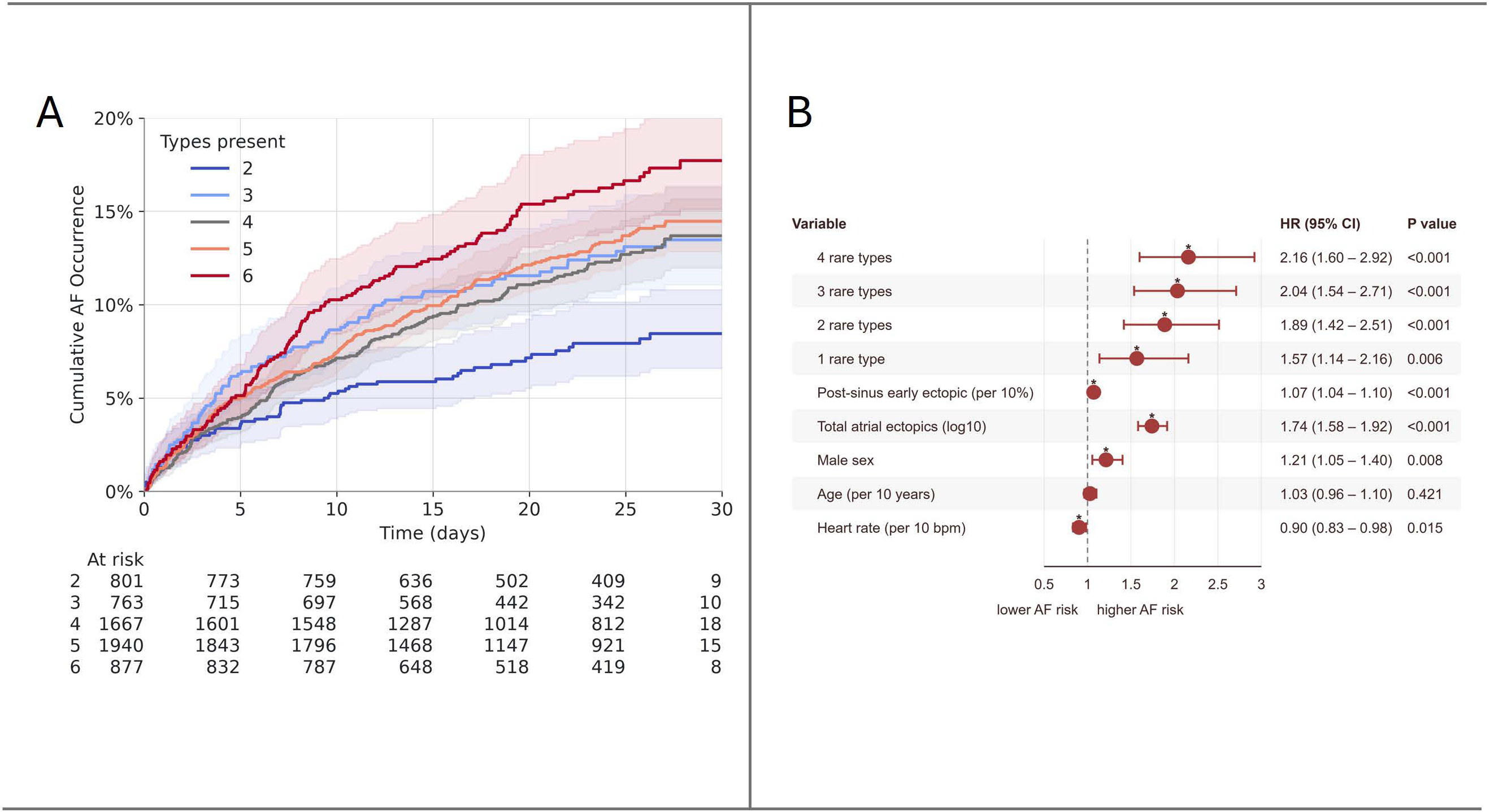
(A) Kaplan–Meier curves showing freedom from AF according to the number of atrial ectopic beat types present within the first 48 hours of ambulatory ECG monitoring. (B) Multivariable Cox regression analysis for AF occurrence including early post-sinus ectopic beat type percentage and number of rare atrial ectopic beat types. Patients with only one type (n=55) were omitted from visualization due to scarce data. * denotes statistical significance

Compared to a model with age, sex, recording duration, mean sinus heart rate and total number of atrial ectopic beats in the first 48h, the model including atrial ectopic type characteristics had a better goodness-of-fit (likelihood ratio test p<0.001) and resulted in somewhat higher C-index: 0.655 (95%CI 0.637-0.674) compared to 0.641 (95%CI 0.623-0.660).

Finally, we report the occurrence of AF during the subsequent monitoring across pre-specified atrial ectopic frequency and type groups (Table 2). Patients with a high (>75%) proportion of post-sinus early ectopic beats in the first 48h subsequently had substantially more AF, across all strata of overall atrial ectopic beat frequency. Among patients with 50-249 PACs daily, AF was detected in 16.1% (95%CI 10.9-21.4%) when the post-sinus early type proportion was high, compared to 5.3% (95%CI 3.3-7.7%) in patients with a high proportion of post-sinus typical beats. This pattern was consistent across age groups. Patients with high post-sinus early proportions and ≥3 different atrial ectopic types had the highest AF occurrence on the subsequent recording, of ≥30% in patients ≥65 years.

**Table 1.** Atrial ectopic beat characteristics by beat type.

| Characteristic | Post-sinus typical (47.4%) | Post-sinus early (40.1%) | Post-sinus tall P (3.1%) | Post sinus escape (1.3%) | Post-ectopic early (4.6%) | Post-ectopic typical (3.4%) |
|---|---|---|---|---|---|---|
| P wave and QRS complex |  |  |  |  |  |  |
| P-wave duration (ms) | **102 ± 22** | 97 ± 24 | **102 ± 22** | **93 ± 25** | 96 ± 21 | 96 ± 23 |
| P-wave amplitude (µV) | 43 ± 90 | 36 ± 94 | **53 ± 87** | 37 ± 235 | 50 ± 89 | **24 ± 98** |
| Net P-wave area (ms·mV)† | 2.34 ± 4.26 | 1.90 ± 4.51 | 2.77 ± 4.12 | **1.26 ± 7.24** | 2.59 ± 4.20 | 1.39 ± 4.75 |
| QRS duration (ms) | 94 ± 20 | 93 ± 19 | 91 ± 20 | **97 ± 22** | **90 ± 19** | 95 ± 22 |
| QT interval (ms) | 394 ± 41 | 400 ± 42 | 387 ± 40 | **423 ± 49** | **382 ± 42** | 396 ± 49 |
| Primary RR intervals |  |  |  |  |  |  |
| Atrial ectopic beat RR interval (ms) | 654 ± 118 | 586 ± 118 | 633 ± 116 | **971 ± 390** | 565 ± 104 | **768 ± 243** |
| Mean sinus RR interval (ms) | 654 ± 118 | 586 ± 118 | 604 ± 97 | **960 ± 391** | 591 ± 106 | **745 ± 242** |
| RR interval preceding atrial ectopic beat (ms) | 847 ± 148 | 976 ± 189 | 891 ± 163 | **1060 ± 339** | **617 ± 143** | 739 ± 255 |
| RR interval following atrial ectopic beat (ms) | 994 ± 182 | **1152 ± 203** | **581 ± 112** | 1056 ± 334 | 874 ± 314 | 844 ± 250 |
| Sinus RR onset (ms) | * | * | * | * | 915 ± 207 | 845 ± 217 |
| Sinus RR offset (ms) | * | * | 1050 ± 223 | 1147 ± 290 | 1090 ± 238 | **887 ± 239** |
| Absolute deviations |  |  |  |  |  |  |
| Coupling-interval onset difference (ms) | * | * | * | * | **-351 ± 182** | -77 ± 144 |
| Coupling-interval offset difference (ms) | * | * | **417 ± 181** | 177 ± 433 | **525 ± 192** | 119 ± 179 |
| Coupling-interval onset–offset difference (ms) | **147 ± 84** | **176 ± 138** | **159 ± 164** | 88 ± 301 | **175 ± 220** | 41 ± 159 |
| Coupling-interval difference to previous beat (ms) | -193 ± 63 | **-390 ± 115** | **-258 ± 128** | -89 ± 481 | -53 ± 123 | 28 ± 87 |
| Coupling-interval difference to next beat (ms) | **340 ± 108** | **566 ± 145** | -52 ± 117 | 86 ± 407 | **309 ± 294** | 76 ± 170 |
| Normalized ratios |  |  |  |  |  |  |
| Coupling-interval onset ratio | * | * | * | * | **0.63 ± 0.13** | 0.91 ± 0.16 |
| Coupling-interval offset ratio | * | * | **1.68 ± 0.31** | **1.35 ± 0.59** | **1.95 ± 0.36** | 1.19 ± 0.24 |
| Coupling-interval onset–offset ratio | 1.18 ± 0.10 | 1.19 ± 0.15 | 1.19 ± 0.19 | 1.15 ± 0.33 | 1.22 ± 0.26 | 1.06 ± 0.18 |
| Coupling-interval ratio to previous beat | 0.77 ± 0.06 | **0.60 ± 0.07** | **0.72 ± 0.11** | 0.98 ± 0.42 | 0.93 ± 0.16 | 1.06 ± 0.16 |
| Coupling-interval ratio to next beat | **1.53 ± 0.17** | **1.99 ± 0.28** | 0.93 ± 0.18 | 1.22 ± 0.57 | **1.57 ± 0.54** | 1.12 ± 0.23 |
| Additional derived measures |  |  |  |  |  |  |
| Exit strategy ratio | 0.97 ± 0.06 | 0.90 ± 0.09 | 0.94 ± 0.12 | 1.06 ± 0.31 | 0.94 ± 0.17 | 0.97 ± 0.14 |
| Normalized local sinus heart rate | 0.47 ± 0.13 | 0.43 ± 0.13 | 0.45 ± 0.13 | **0.41 ± 0.16** | 0.44 ± 0.14 | **0.49 ± 0.18** |

Electrocardiographic and characteristics of atrial ectopic beat types. Values are mean ± standard deviation. **Additional information regarding variable definitions is found in Supplemental Figure 1.** Blue and orange shading indicate values below and above the mean across beat types, respectively, with darker shading indicating greater deviation from the mean.
\*Sinus RR onset and offset are the preceding and subsequent sinus-to-sinus intervals surrounding the sampled beat. For isolated N-type ectopics these are the same as the immediately adjacent RR intervals; for S-type ectopics they describe the sinus rhythm before and after the ectopic sequence.

**Table 2.**
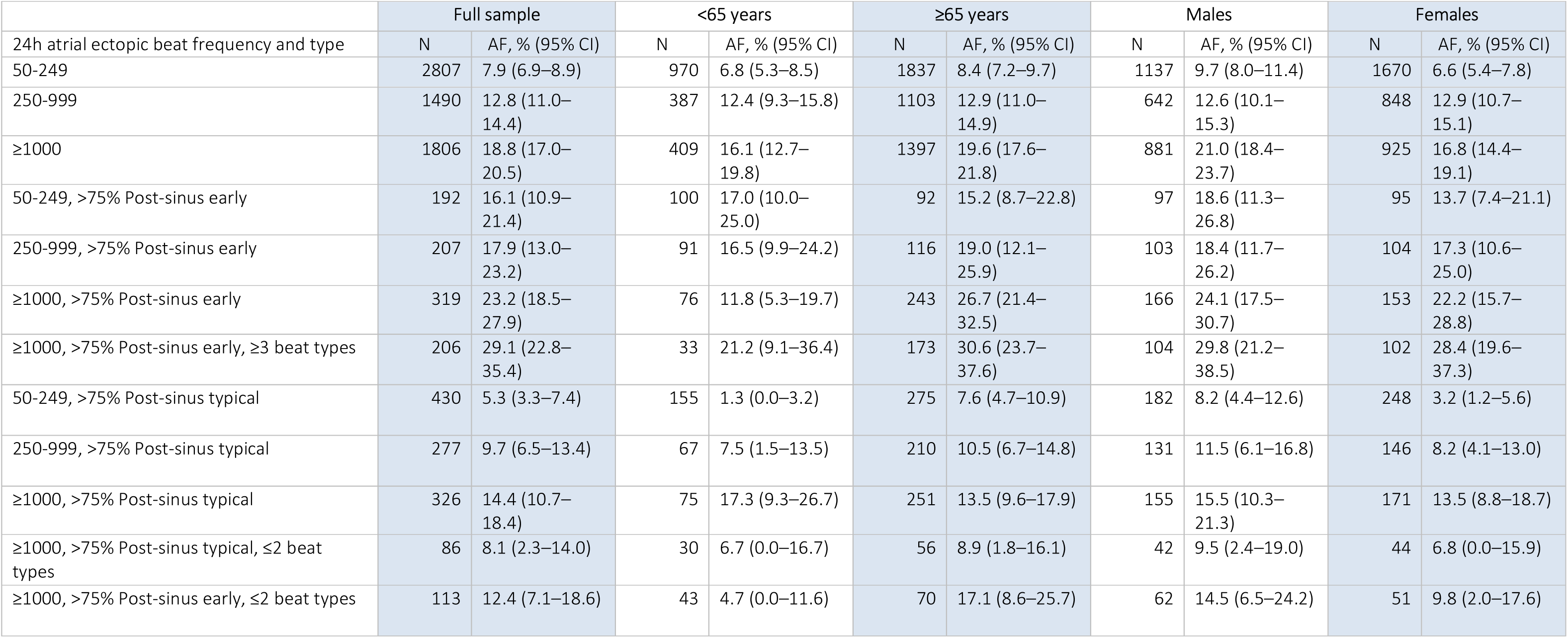
- AF occurrence according to atrial ectopic beat frequency and subtype distrib.

|  | Full sample |  | <65 years |  | ≥65 years |  | Males |  | Females |  |
| 24h atrial ectopic beat frequency and type | N | AF, % (95% CI) | N | AF, % (95% CI) | N | AF, % (95% CI) | N | AF, % (95% CI) | N | AF, % (95% CI) |
|---|---|---|---|---|---|---|---|---|---|---|
| 50-249 | 2807 | 7.9 (6.9–8.9) | 970 | 6.8 (5.3–8.5) | 1837 | 8.4 (7.2–9.7) | 1137 | 9.7 (8.0–11.4) | 1670 | 6.6 (5.4–7.8) |
| 250-999 | 1490 | 12.8 (11.0–14.4) | 387 | 12.4 (9.3–15.8) | 1103 | 12.9 (11.0–14.9) | 642 | 12.6 (10.1–15.3) | 848 | 12.9 (10.7–15.1) |
| ≥1000 | 1806 | 18.8 (17.0–20.5) | 409 | 16.1 (12.7–19.8) | 1397 | 19.6 (17.6–21.8) | 881 | 21.0 (18.4–23.7) | 925 | 16.8 (14.4–19.1) |
| 50-249, >75% Post-sinus early | 192 | 16.1 (10.9–21.4) | 100 | 17.0 (10.0–25.0) | 92 | 15.2 (8.7–22.8) | 97 | 18.6 (11.3–26.8) | 95 | 13.7 (7.4–21.1) |
| 250-999, >75% Post-sinus early | 207 | 17.9 (13.0–23.2) | 91 | 16.5 (9.9–24.2) | 116 | 19.0 (12.1–25.9) | 103 | 18.4 (11.7–26.2) | 104 | 17.3 (10.6–25.0) |
| ≥1000, >75% Post-sinus early | 319 | 23.2 (18.5–27.9) | 76 | 11.8 (5.3–19.7) | 243 | 26.7 (21.4–32.5) | 166 | 24.1 (17.5–30.7) | 153 | 22.2 (15.7–28.8) |
| ≥1000, >75% Post-sinus early, ≥3 beat types | 206 | 29.1 (22.8–35.4) | 33 | 21.2 (9.1–36.4) | 173 | 30.6 (23.7–37.6) | 104 | 29.8 (21.2–38.5) | 102 | 28.4 (19.6–37.3) |
| 50-249, >75% Post-sinus typical | 430 | 5.3 (3.3–7.4) | 155 | 1.3 (0.0–3.2) | 275 | 7.6 (4.7–10.9) | 182 | 8.2 (4.4–12.6) | 248 | 3.2 (1.2–5.6) |
| 250-999, >75% Post-sinus typical | 277 | 9.7 (6.5–13.4) | 67 | 7.5 (1.5–13.5) | 210 | 10.5 (6.7–14.8) | 131 | 11.5 (6.1–16.8) | 146 | 8.2 (4.1–13.0) |
| ≥1000, >75% Post-sinus typical | 326 | 14.4 (10.7–18.4) | 75 | 17.3 (9.3–26.7) | 251 | 13.5 (9.6–17.9) | 155 | 15.5 (10.3–21.3) | 171 | 13.5 (8.8–18.7) |
| ≥1000, >75% Post-sinus typical, ≤2 beat types | 86 | 8.1 (2.3–14.0) | 30 | 6.7 (0.0–16.7) | 56 | 8.9 (1.8–16.1) | 42 | 9.5 (2.4–19.0) | 44 | 6.8 (0.0–15.9) |
| ≥1000, >75% Post-sinus early, ≤2 beat types | 113 | 12.4 (7.1–18.6) | 43 | 4.7 (0.0–11.6) | 70 | 17.1 (8.6–25.7) | 62 | 14.5 (6.5–24.2) | 51 | 9.8 (2.0–17.6) |

## Discussion

Using an AI pipeline that extracted detailed morphology and timing features from more than half a million atrial ectopic beats, we identified six distinct electrocardiographic types. Two types dominated, and one of these, the early post-sinus type, comprising 40% of total atrial ectopic beats and characterized by short coupling intervals and long compensatory pauses, was independently associated with near-term AF occurrence across the full range of ectopic beat burden and in all age groups. The presence of multiple types of atrial ectopics in the same patient was also associated with increased AF occurrence. Our findings indicate that a minority of atrial ectopics drive the near-time AF risk, and that an automated pipeline can be used to identify high risk beats and patients.

Previous studies support biological plausibility for the identification of atrial ectopics from different anatomical origins and electrophysiological mechanisms.^9,17^ In this study, the highest risk type had the shortest coupling intervals and longest compensatory pauses; these features are concordant with pulmonary vein or other focal atrial ectopics associated with high risk of paroxysmal AF.^9^ This type also tended to occur at higher underlying heart rates. In contrast, the other dominant type, the typical post-sinus ectopic, had longer coupling intervals, shorter compensatory pauses and occurred at lower heart rates, thus disrupting the underlying rhythm less. There was an inverse correlation between early and typical post-sinus ectopics in this population selected for higher atrial ectopic beat frequencies, explaining why high proportions of atrial ectopics in this group appeared protective as regards AF risk. The early post-ectopic type had a similar electrocardiographic profile as the high risk early post-sinus type, but occurred after an atrial ectopic beat, and its presence was also associated with higher AF occurrence. Experimental and clinical data confirm that frequent short-coupled atrial ectopic beats promote atrial fibrosis and myopathy more potently than longer-coupled ectopy. ^10^ Shorter coupling intervals of atrial ectopics has also been found to be associated with future AF in a substudy of the STROKESTOP trial. ^18^ Atrial ectopics with higher P-wave amplitude and prolonged duration are more concordant with a left atrial or posterior foci, or ectopy arising in the presence of intra-atrial conduction delay. ^11,19,20^ The post-sinus escape type, featuring short P-wave duration and minimal perturbation of RR intervals, is consistent with more benign right atrial or perisinus node ectopy, and was not associated with AF occurrence in multivariable models, although there was limited statistical power for this and all of the other infrequent atrial ectopic beat types.^20^ The rare types were associated with higher AF occurrence when several of them were present in the same patient, a condition which may indicate a more widespread atrial cardiomyopathy.^11,16^

Clustering approaches have been used previously to identify clinically meaningful subgroups, for example of heart failure patients. ^21,22^ The AI pipeline developed in this study is novel, however, in combining a CNN feature extraction model to extract detailed data regarding selected individual beats in a long-term recording consisting of several hundred thousand beats per patient, and performing an unsupervised clustering model based on these results. Our results indicate that AI-based phenotyping can be developed to approximate site-specific AF trigger profiles that have previously required invasive mapping.

These findings could have practical applications to the rapidly expanding use of consumer-facing rhythm-monitoring devices. Contemporary monitoring practices create an opportunity of AF detection. However, they come with a rapidly increasing need to rule out AF in individuals who have received an alert of an irregular rhythm which may be AF.^3,23–26^ Several studies, including a meta-analysis including nearly 200,000 individuals without known AF showed that frequent atrial ectopic beats on 24–48-hour Holter monitoring are associated with an almost three-fold higher risk of AF occurrence, as well as higher risks of first stroke and all-cause mortality.^5–8,27^ In the absence of frequent atrial ectopics the risk of AF is low, but atrial ectopic beats are common in elderly populations who are most likely to have actionable AF.^11,28–30^ Our automated pipeline for identifying atrial ectopic beats associated with less AF risk could thus be developed to avoid long-term monitoring in some patients, while at the same time identifying patients with very high risk of AF who need long-term monitoring.

Several limitations should be considered. First, the study population consisted of patients referred for clinical ambulatory ECG monitoring, and we selected patients with at least 50 atrial ectopic beats daily in the first two days, which may limit direct translation to population-based screening settings. We did not have information on prior clinical diagnoses, and the population may thus include patients who have had AF episodes previously. Second, signals were collected from a single device, and broader external validation is needed to confirm reproducibility across devices, lead configurations, populations, and monitoring indications. Third, atrial ectopics were extracted during the first 48 hours of recording, and AF was assessed during the remaining monitoring period; this design supports near-term AF episode prediction but does not address long-term AF incidence prediction beyond the monitoring window. Finally, while we used a large patient population sample and characterized more than half a million atrial ectopic beats, there was limited statistical power to detect individual associations between the infrequent beat types and near-time AF occurrence.

## Conclusion

We developed a novel AI pipeline and identified six atrial ectopic beat types with different electrocardiographic morphology and timing characteristics, of which two accounted for almost 90% of atrial ectopic beats. An early post sinus atrial ectopic type with short coupling intervals and long compensatory pauses comprised 40% of all atrial ectopic beats and was associated with substantially higher near-time AF occurrence, as was the presence of multiple atrial ectopic types in the same patient. Our findings can be used to identify patients in whom long-term ECG monitoring is more or less likely to result in an AF diagnosis.

## Disclosures

NLvV received a speaker fee from Daiichi-Sankyo. WFM has received consulting fees from AtriCure. APB has received speaker fees from Bristol-Myers Squibb and AstraZeneca, and participates in an educational program supported by Boston Scientific (Fellowship Herzrhythmus). He serves as Principal Investigator of the INTERCEPT trial funded by Javelin Medical. YB received a research grant from Boston Scientific. TVG reports consulting fees from Medtronic and Boston Scientific. JBG reports honoraria as a lecturer from MicroPort CRM and Abbott, unrestricted grant support for a fellowship from Abbott, and is a shareholder of CorifyCare SL. PK reports speaker fees from Bristol-Myers Squibb/Pfizer and research grants from the Swiss National Science Foundation, the Swiss Heart Foundation, the Foundation for Cardiovascular Research Basel and the Machaon Foundation. PP reports speaker fees from Bristol-Myers Squibb/Pfizer and Medtronic and consulting fees from Tenaya Therapeutics. ES has received institutional remunerations for lectures from Abbott, AstraZeneca, Bristol-Myers Squibb/Pfizer, Boston Scientific, Johnson & Johnson and has an institutional research grant with Medtronic. MR reports consultancy fees from Bayer (OCEANIC-AF national PI) and InCarda Therapeutics (RESTORE-SR national PI) to the institution. JSH has research grants and speaking fees from Bristol-Myers Squibb/Pfizer, Boehringer Ingelheim, Boston Scientific, Novartis, Medtronic and Servier. LSJ receives consulting fees from MEDICALgorithmics. All other authors declare no conflicts of interest.

## Funding

LSJ is funded by the Swedish Heart- and Lung Foundation (grant 2024-0849) and the Swedish Research Council (grant 2022-00903). PGP is funded by the Swedish Heart-Lung Foundation (grant 2023-0525) ES is supported by the Stockholm County Council (clinical researcher appointment), the Swedish Research Council (DNR 2022-01466), the Swedish Heart and Lung Foundation and CIMED,

## Author contributions

NLvV and LSJ conceived the study and prepared the initial and subsequent drafts of the manuscript, with substantial contributions from WFM and JSH. EGD, MK, and AE developed the AI models used in the study according to directions from LSJ, and performed the statistical analyses. NLvV, LSJ, and AE designed the figures. All authors contributed to the interpretation of the findings, critically reviewed and revised the manuscript for important intellectual content, and approved the final version of the manuscript.

## Data access / responsibility statement

All authors had full access to all the data in the study, take responsibility for the integrity of the data and the accuracy of the data analysis, and accept responsibility for the decision to submit the manuscript for publication.

## Notes

### Clinical Trial

NA

### Author Declarations

The Swedish Ethical Review Authority waived the requirement for ethical approval (decision 2019-03227) and did not consider individual informed consent necessary.

